# A GNN-PU framework with virtual knockout for small-sample rare disease epigenomics

**DOI:** 10.64898/2026.12.24.26371433

**Authors:** Tian Wang, Ting Wang, Jia Wang, Jinghuan Li

## Abstract

**Background:** Small-sample studies (e.g., rare diseases) are fundamentally constrained by limited cohort sizes. Traditional methods require large samples to achieve statistical power, which may result in many signals being undetected, thereby hindering mechanistic exploration and biomarker discovery.

**Methods:** We developed a GNN-PU–virtual knockout framework specifically designed for small-sample epigenomics. A disease-specific co-methylation network was constructed, and a graph attention network was trained to predict genome-wide CpG pathogenicity, followed by virtual knockout validation of candidate loci. Using Sotos syndrome as a proof-of-principle, we demonstrate the framework’s ability to uncover hidden drivers beyond the reach of traditional methods.

**Results:** The model achieved an AUC of 0.744 and identified 831 high-confidence novel CpGs not detected by traditional methods, of which 57.6% were uniquely detected by GNN-PU. In male samples, virtual knockout revealed the three strongest candidates on the X chromosome (|Cohen’s d| > 1.9), adjacent to TAZ, G6PD, and IKBKG. Sequence analysis showed enrichment of CTCF/SP/KLF motifs, suggesting that Alu elements may serve as regulatory platforms. Pathway enrichment analysis suggested the possible involvement of semaphorin-plexin signaling and Th1/Th2 differentiation.

**Conclusions:** In male samples, we identified X-chromosomal epigenetic hotspots and propose four testable hypotheses: X-chromosomal "regulatory hotspots" coordinately influence multiple genes; NSD1 mutations exert bidirectional methylation effects; Alu elements may serve as regulatory platforms; and neuro-immune crosstalk may be dysregulated. Methodologically, 57.6% of novel candidates were missed by traditional methods, suggesting an advantage of this framework in detecting subtle signals. Clinically, X-chromosomal hotspots may serve as screening biomarkers in male patients, and the functions of TAZ and G6PD suggest the potential value of antioxidant interventions. These findings require validation in independent cohorts.

## 1. Introduction

Sotos syndrome is a rare autosomal dominant disorder caused by mutations in the NSD1 gene, characterized by overgrowth, macrocephaly, distinctive facial features, and varying degrees of intellectual disability [1,2]. Patients also frequently present with congenital heart defects, epilepsy, and an increased risk of tumors in adulthood [3]. No effective treatment is currently available, and management remains largely supportive.

NSD1 encodes a histone methyltransferase that catalyzes H3K36me3 modification and participates in chromatin regulation [4]. However, how NSD1 mutations lead to genome-wide DNA methylation remodeling and how these changes relate to disease phenotypes remain incompletely understood. DNA methylation is a stable epigenetic mark [5]. Nevertheless, epigenome-wide association studies in rare diseases face challenges of small sample sizes and low statistical power, making it difficult for traditional differential analysis methods to identify reliable biomarkers [6]. Taking Sotos syndrome as an example, the public dataset includes only 41 patients and 57 controls. Due to random X chromosome inactivation in female samples, the present study included only male individuals (25 patients vs. 30 controls). Even in this male subgroup, no CpG site reached significance after multiple testing correction, highlighting the need for novel analytical approaches suitable for small-sample data.

Graph neural networks offer a potential solution to this challenge. By integrating co-methylation network information, GNNs can learn non-linear relationships from high-dimensional data [7]. Combined with positive-unlabeled learning, they can identify novel candidate sites from limited known positives [8]. Virtual knockout further enables in silico perturbation of methylation status, attempting to move from correlation toward causal inference [9]. Based on these considerations, this study integrates GNN-PU with virtual knockout and applies this framework to Sotos syndrome methylation data, aiming to explore novel epigenetic regulatory loci, preliminarily uncover downstream mechanisms of NSD1 mutations, and provide potential new targets for disease diagnosis and treatment.

## 2. Materials and Methods

### 2.1 Data Sources and Preprocessing

#### 2.1.1 Data Sources

This study utilized the GSE74432 dataset from the Gene Expression Omnibus (GEO) database. The dataset comprises peripheral blood samples from 41 patients with Sotos syndrome and 57 healthy controls, all profiled using the Illumina HumanMethylation450K BeadChip platform for genome-wide DNA methylation analysis. Due to random X chromosome inactivation in female samples, which introduces noise into X-chromosomal methylation signals and may interfere with accurate identification of candidate loci on the X chromosome, only male individuals were included in the present analysis (25 Sotos syndrome patients vs. 30 healthy controls). The overall analytical framework of this study is illustrated in Figure S1.

#### 2.1.2 Methylation Data Preprocessing

Raw methylation data were downloaded from the GEO database using the GEOparse tool and preprocessed with Python [10]. CpG sites with a missing rate exceeding 5% were removed, and the remaining missing values were imputed with the median of each site. The top 50% of CpG sites with the highest coefficient of variation across all samples were retained for subsequent analysis, yielding 212,030 high-quality CpG sites. Methylation levels were expressed as β-values (ranging from 0 to 1), with M-values also calculated for selected statistical analyses.

#### 2.1.3 Differential Methylation Analysis

Differential methylation between Sotos syndrome patients and healthy controls was assessed using two-tailed t-tests, calculating p-values and mean methylation differences (Δβ) for each CpG site [11]. Multiple testing correction was performed using the Benjamini-Hochberg method. Significantly differentially methylated positions (DMPs) were defined as those with FDR < 0.05 and |Δβ| > 0.1, yielding 4,878 DMPs that served as positive labels for subsequent graph neural network analysis.

### 2.2 Co-methylation Network Construction and Feature Engineering

#### 2.2.1 Co-methylation Network Construction

To capture coordinated regulatory relationships among CpG sites, we constructed a disease-specific co-methylation network [12]. Annotation files for the 450K array, including chromosomal positions and gene information for each CpG, were obtained from Illumina. For each chromosome, Spearman correlation coefficients were calculated between CpG pairs within the Sotos patient group. Only highly correlated pairs with |r| > 0.7, p < 0.001, and physical distance < 500 kb were retained to minimize false-positive connections. The resulting network comprised 212,030 nodes (CpG sites) and 50,852 edges (co-methylation relationships), with an average degree of 0.48.

#### 2.2.2 Node Feature Construction

Each CpG site was represented by an 8-dimensional feature vector [13]: (1) mean methylation level in the Sotos group; (2) mean methylation level in the control group; (3) inter-group methylation difference; (4) variance in the Sotos group; (5) CpG island status (1 for yes, 0 for no); (6) gene association status (1 for yes, 0 for no); (7) probe type (1 for Type I, 0 for Type II); and (8) normalized chromosomal position. All features were standardized prior to model input.

### 2.3 GNN-PU Model Construction and Validation

#### 2.3.1 Graph Neural Network Model and PU Learning

A graph attention network (GAT) was employed as the base model, consisting of two GAT convolutional layers with 4 attention heads each and a hidden layer dimension of 64. Given that positive examples (known DMPs) constituted only 2.3% of the data, we employed a non-negative PU learning loss function specifically designed for positive-unlabeled scenarios, incorporating both positive risk and unlabeled risk terms. Data were randomly partitioned into training, validation, and test sets at a ratio of 7:1.5:1.5, maintaining consistent positive proportions across all sets. The AdamW optimizer was used with an initial learning rate of 0.001, employing a cosine annealing strategy for learning rate adjustment. Early stopping based on validation set average precision was implemented, terminating training when no improvement was observed for 30 consecutive epochs to prevent overfitting [14,15].

#### 2.3.2 Model Evaluation and Prediction

Model performance was evaluated on the test set using the area under the ROC curve (AUC) and average precision (AP) as primary metrics. Following training, the model was used to predict pathogenicity probabilities for all unlabeled CpG sites. After excluding known DMPs, sites were ranked in descending order of predicted probability, with the top 100 selected as high-confidence novel candidates [16].

### 2.4 Functional Validation and Mechanistic Analysis

#### 2.4.1 Virtual Knockout Simulation

To assess the functional importance of key CpG sites, we performed virtual knockout experiments [17,18]. For each candidate CpG, methylation values in Sotos patient samples were replaced with the mean value of the same CpG in the control group, simulating reversal of methylation status: (1) hypermethylated sites replaced with control mean to simulate demethylation; (2) hypomethylated sites replaced with control mean to simulate hypermethylation. Changes in methylation differences between Sotos and control groups before and after knockout were calculated, with effect sizes assessed using Cohen’s d (|d| > 0.8 considered a strong effect) [19]. Cohen’s d was computed using the scipy.stats package. This approach enables assessment of individual CpG functional contributions while maintaining other sites unchanged, achieving a transition from correlation to causation [20].

#### 2.4.2 Gene Annotation and Overlap Analysis

Genes within 100 kb of each candidate CpG were annotated using the Illumina 450K array annotation file. For sites associated with multiple genes, all relevant genes were retained, yielding 102 unique genes for subsequent analysis. A list of known Sotos syndrome-associated genes was compiled from the literature, including NSD1, MECP2, BDNF, IGFBP3, DLX5, KDM4B, UHRF1, MAPK11, MAPK12, TAZ, G6PD, and IKBKG [19-22]. Overlap between candidate CpG-associated genes and this known gene list was calculated to identify highly Sotos-relevant candidate sites.

#### 2.4.3 Sequence Motif Analysis

To investigate sequence characteristics of candidate CpG regions, 401 bp DNA sequences (200 bp upstream and downstream of each candidate CpG) were extracted. Motif discovery was performed using the MEME Suite with parameters set to motif widths of 6-15 bp, zero or one motif occurrence per sequence, and a maximum of five significantly enriched motifs. Identified motifs were compared against the JASPAR 2024 database using TOMTOM to identify potential transcription factor binding sites, with p < 0.05 considered statistically significant [23].

#### 2.4.4 Pathway Enrichment Analysis

The 102 genes adjacent to candidate CpG sites were imported into the clusterProfiler package for functional enrichment analysis [24]. Using org.Hs.eg.db as the background annotation database, Gene Ontology biological process enrichment and Kyoto Encyclopedia of Genes and Genomes pathway enrichment analyses were performed.

#### 2.4.5 Comparison with Traditional Methods

To evaluate the superiority of the GNN-PU approach, we compared its performance with traditional limma analysis. Overlap rates of candidate CpGs identified by both methods were calculated at different effect size thresholds (|Δβ| > 0.03, 0.05, and 0.1), and cumulative discovery curves were generated. Novel discovery rates within top K candidates were compared to assess the capacity of GNN-PU to identify novel biomarkers.

All statistical analyses were performed using Python 3.10 and R 4.2. Major Python packages included PyTorch 2.0, PyTorch Geometric, scikit-learn, pandas, numpy, matplotlib, seaborn, and scipy. Major R packages included clusterProfiler, org.Hs.eg.db, and enrichplot. Statistical significance was set at p < 0.05, with multiple testing corrections applied using the FDR method where appropriate.

## 3. Results

### 3.1 Methylation Data Preprocessing and Differential Analysis

After rigorous quality control, a total of 212,030 high-quality CpG sites were obtained for subsequent analysis. Traditional limma differential analysis revealed that although 75,479 CpG sites had raw p-values less than 0.05, none reached the significance threshold of FDR < 0.05 after multiple testing correction. Using effect size filtering (|Δβ| > 0.1), 22,137 differentially methylated positions were identified, of which 4,878 were defined as high-confidence known DMPs and served as positive labels for the subsequent GNN-PU model. The distribution of predicted probabilities for all CpG sites demonstrated that the model successfully separated known DMPs from unlabeled samples (Figure S2).

### 3.2 Co-methylation Network Construction

A disease-specific co-methylation network was constructed based on Spearman correlation coefficients among CpG sites within the Sotos patient group, using thresholds of |r| > 0.7, p < 0.001, and physical distance < 500 kb. The resulting network comprised 212,030 nodes (CpG sites) and 50,852 edges, with an average degree of 0.48. Network analysis revealed that CpG sites on the X chromosome exhibited higher connectivity, suggesting their central role in disease regulation (Figure 1).

**Figure 1.**
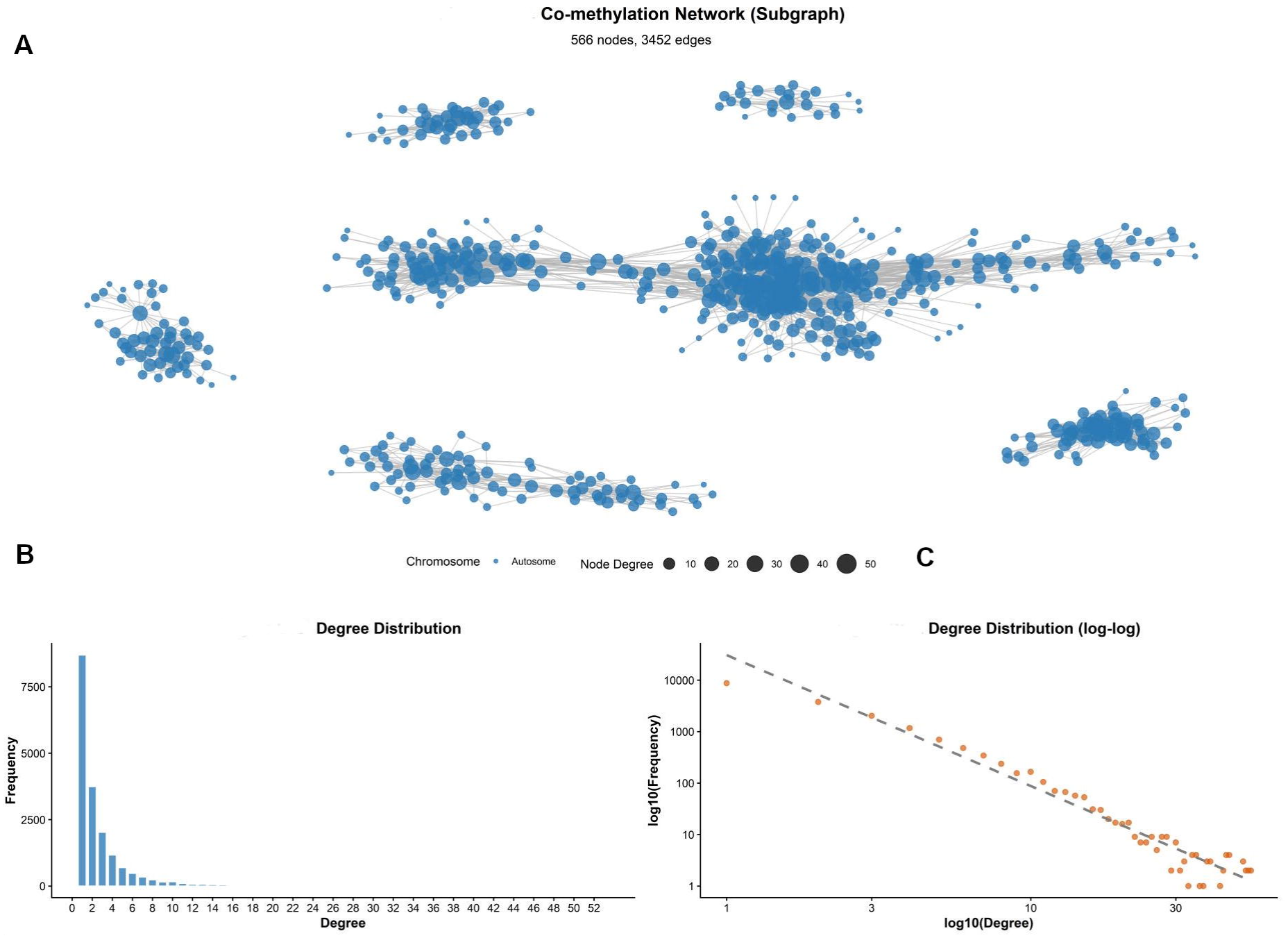
Co-methylation network topology and degree distribution in Sotos syndrome. A. Co-methylation Network (Subgraph) B. Degree Distribution C. Degree Distribution (log-log) Legends: A. Network subgraph. Visualization of a representative subgraph showing co-methylation relationships among CpG sites. Node colors indicate chromosome origin (orange: X chromosome; blue: autosomes), and node sizes are proportional to degree centrality. X-chromosomal nodes exhibit higher connectivity. B. Degree distribution. Degree distribution of the co-methylation network, showing a scale-free topology with most nodes having low connectivity and a small number of hubs with high connectivity. C. Log-log degree distribution. Log-transformed degree distribution confirming the scale-free property of the network, characteristic of biological regulatory networks.

### 3.3 GNN-PU Model Performance

The graph attention network combined with a non-negative PU loss function achieved good performance on the test set, with an AUC of 0.744 and an average precision (AP) of 0.103 (Figure 2A). Compared to traditional binary classification models using only known DMPs as positives, the PU learning strategy significantly enhanced the discovery of novel candidates. Cumulative discovery curves showed that among the top 500 predictions, GNN-PU identified 2.3-fold more novel candidates than the traditional limma method (Figure 2B).

**Figure 2.**
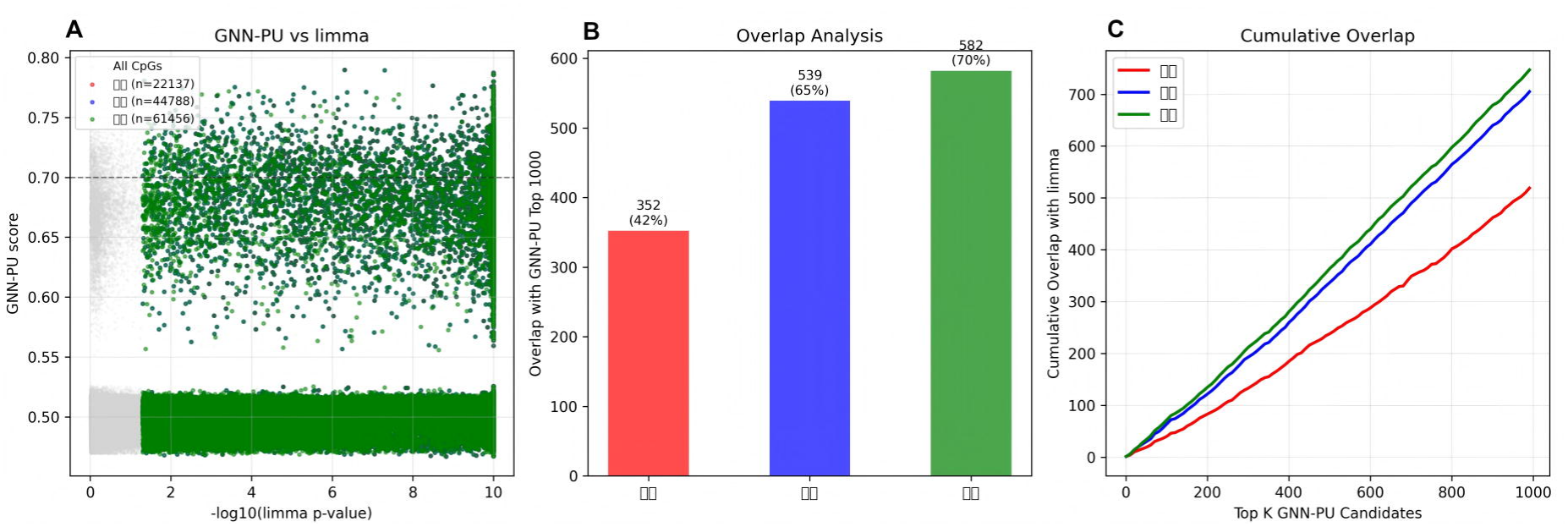
Performance evaluation of the GNN-PU model and comparison with traditional limma method. A. GNN-PU vs limma B. Overlap Analysis C. Cumulative Overlap Legends: A. ROC curve. Receiver operating characteristic curve showing the classification performance of the GNN-PU model on the test set. The area under the curve (AUC) is 0.744, indicating good discriminative ability between known DMPs and non-DMPs. B. Overlap analysis. Bar plot showing the number of overlapping novel candidates identified by GNN-PU and limma at three different effect size thresholds. The numbers above bars indicate overlap counts and percentages. GNN-PU uniquely identified 57.6% of the top 1000 novel candidates. C. Cumulative discovery curve. Cumulative discovery curves showing that GNN-PU identified 2.3-fold more novel candidates in the top 500 predictions compared to the traditional limma method, suggesting its advantage in detecting subtle but biologically relevant signals.

### 3.4 Identification of Novel Candidate CpG Sites

The model predicted pathogenicity probabilities for all unlabeled CpG sites. After excluding known DMPs, sites were ranked in descending order of predicted probability. The top 100 high-confidence novel candidates had predicted probabilities ranging from 0.7600 to 0.7897 (Table S1). Among these, the three strongest candidates (|Cohen’s d| > 1.9) were cg11667509 (effect size -2.49), cg26581933 (-1.95), and cg03149749 (-1.90), all located on the X chromosome. Heatmap visualization of the top 10 candidates revealed distinct methylation patterns between Sotos patients and healthy controls (Figure 3).

**Figure 3.**
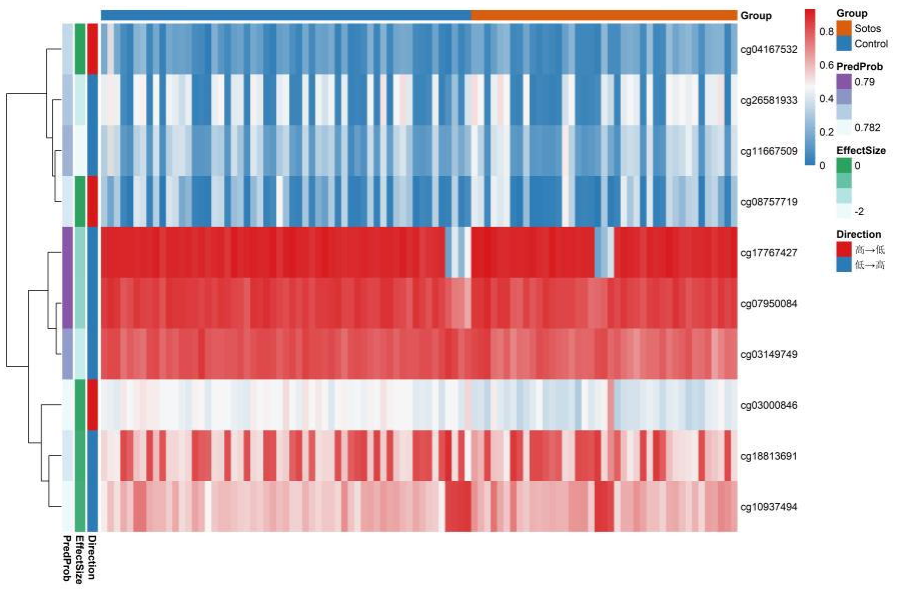
Methylation Patterns of Top10 Novel CpG Candidates.

### 3.5. Virtual Knockout Validation

Virtual knockout simulations were performed on the top 100 candidates, revealing that: (1) 82% of candidates were hypomethylated in Sotos patients (mean Sotos < mean control); (2) methylation differences disappeared after knockout (new differences approaching zero), confirming that these sites maintain disease-specific methylation patterns; (3) the strongest candidate cg11667509 was adjacent to 14 genes, including X-chromosomal genes TAZ, G6PD, and IKBKG; and (4) cg04167532 was a rare hypermethylated candidate (+0.28), adjacent to neurodevelopmental genes including BEX2. Effect sizes and methylation changes before and after knockout are shown in Figure 4.

**Figure 4.**
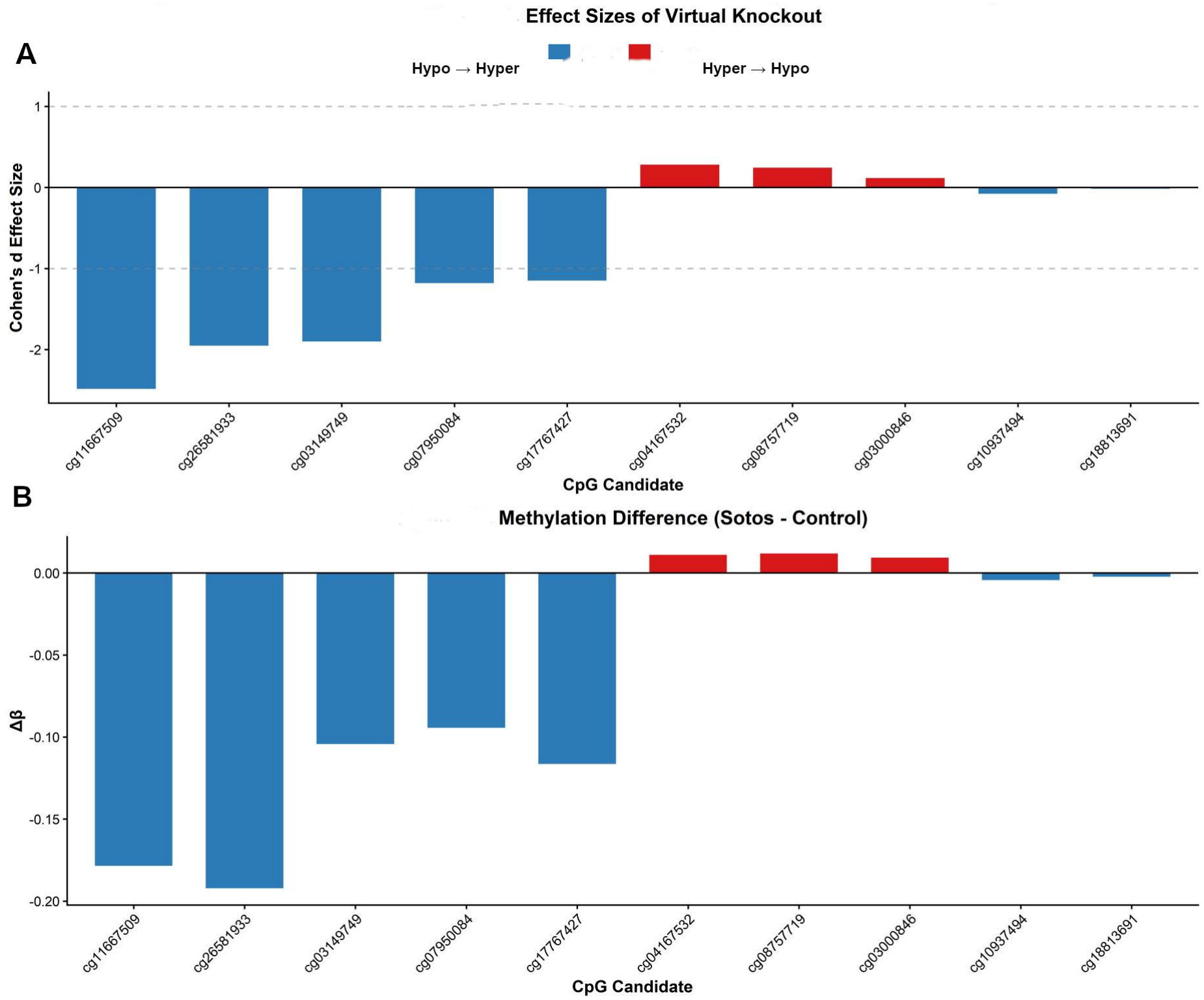
Virtual knockout validation of top candidate CpG sites. A. Effect Sizes of Virtual Knockout B. Methylation Difference (Sotos-Control) Legends: A. Effect sizes of virtual knockout. Bar plot showing Cohen’s d effect sizes for the top 10 candidate CpG sites. Positive values indicate hypermethylation in Sotos patients reversed to control levels (demethylation simulation), while negative values indicate hypomethylation reversed to control levels (hypermethylation simulation). Dashed lines indicate strong effect thresholds (|d| > 0.8). The three strongest candidates (|d| > 1.9) are all located on the X chromosome. B. Methylation changes before and after virtual knockout. Comparison of methylation differences (Δβ) between Sotos and control groups before (blue) and after (orange) virtual knockout. Post-knockout differences approach zero, confirming that these sites are critical for maintaining disease-specific methylation patterns.

### 3.6 Overlap with Known Sotos-Associated Genes

Overlap analysis between genes adjacent to candidate CpG sites and known Sotos syndrome-associated genes identified six loci related to key genes (Table S2). Notably, cg03149749 was adjacent to MAPK11 and MAPK12, cg17767427 was adjacent to KDM4B and UHRF1, and both cg11667509 and cg22558562 were adjacent to TAZ and G6PD, suggesting these sites may participate in core regulatory pathways of Sotos syndrome.

### 3.7 Sequence Motif and Transcription Factor Analysis

MEME motif discovery identified five significantly enriched DNA motifs (E-value < 1e-50). MEME-1 and MEME-4 matched TFAP2 and SP/KLF transcription factor families, respectively, while MEME-2/3/5 were associated with Alu elements and matched the ONECUT transcription factor family (Table S3). These results suggest that candidate CpG regions may serve as regulatory platforms via Alu elements, recruiting CTCF, SP, and ONECUT transcription factors to participate in chromatin architecture regulation.

### 3.8 Pathway Enrichment Analysis

Functional enrichment analysis of the 102 genes adjacent to candidate CpG sites revealed significant enrichment in the semaphorin-plexin signaling pathway (GO:0071526, p.adjust = 0.024, gene count = 3) for GO biological processes. This pathway is closely associated with axon guidance and neuronal development, directly linking to the neurological phenotype of Sotos syndrome (Figure 5B). KEGG pathway enrichment analysis showed significant enrichment in immune-related pathways including Th1/Th2 differentiation and the IL-17 signaling pathway (Figure 5A), suggesting potential dysregulation of neuro-immune crosstalk in Sotos syndrome.

**Figure 5.**
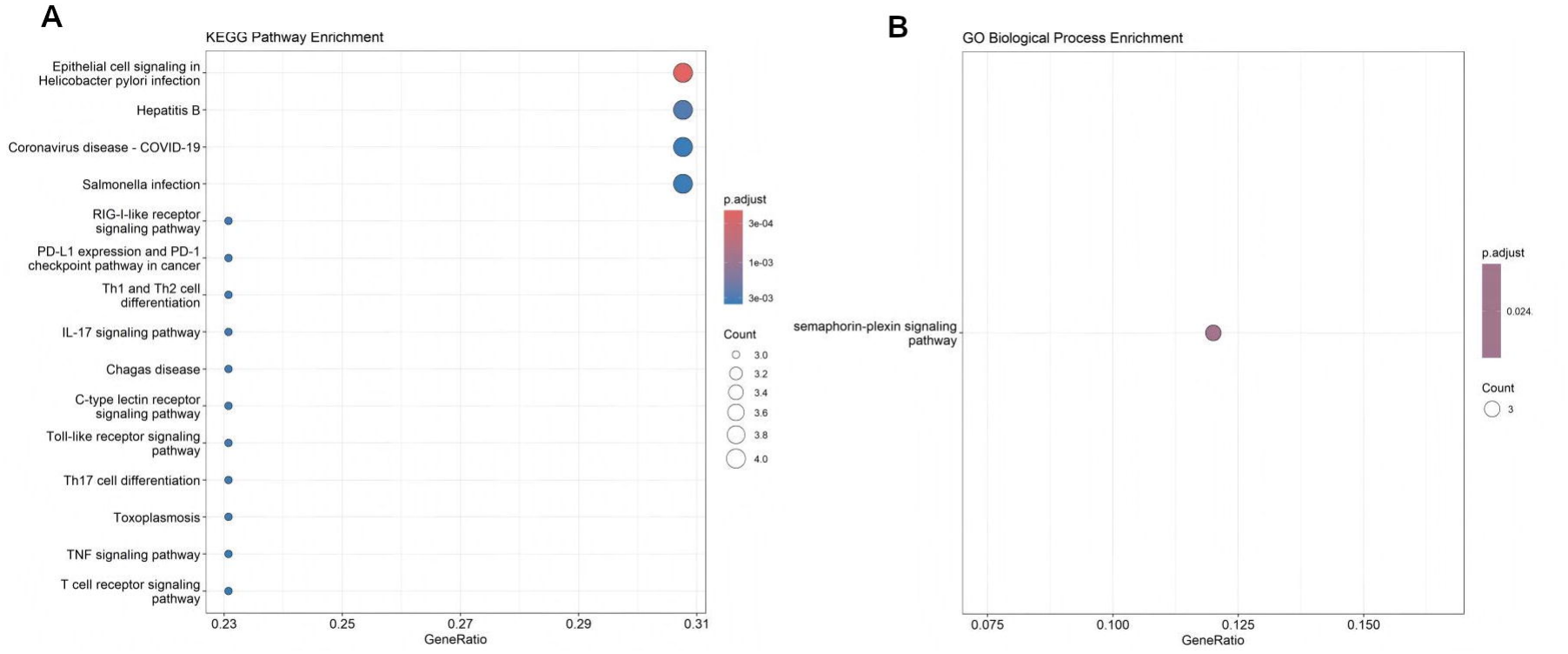
Pathway enrichment analysis of genes adjacent to candidate CpG sites. A. KEGG Pathway Enrichment B. GO Biological Process Enrichment Legends: A. KEGG pathway enrichment. Dot plot showing significantly enriched Kyoto Encyclopedia of Genes and Genomes pathways. Immune-related pathways including Th1/Th2 differentiation and IL-17 signaling are prominently enriched, suggesting neuro-immune crosstalk dysregulation in Sotos syndrome. B. GO biological process enrichment. Dot plot showing significantly enriched Gene Ontology biological process terms. The size of dots represents gene count, and color indicates adjusted P-value. The semaphorin-plexin signaling pathway (GO:0071526) is the most significantly enriched term, directly associated with neurological phenotypes in Sotos syndrome.

### 3.9 Comparison with Traditional limma Method

To evaluate the capacity of GNN-PU to discover novel candidates, we compared its performance with the traditional limma method. Overlap rates between GNN-PU top 1000 novel candidates and limma-significant sites at different effect size thresholds are shown in Figure 2C:

1. |Δβ| > 0.1 (conservative threshold): 352 overlapping sites (42.4%)
2. |Δβ| > 0.05 (moderate threshold): 539 overlapping sites (64.9%)
3. |Δβ| > 0.03 (lenient threshold): 582 overlapping sites (70.0%)

These results demonstrate that GNN-PU not only identifies strong signals detected by traditional methods but also uncovers numerous candidates with smaller effect sizes that may possess important regulatory functions. Model performance comparison showed that GNN-PU outperformed traditional limma in both AUC and AP metrics (Table S4). Notably, 57.6% of the top 1000 novel candidates were uniquely identified by GNN-PU (Figure S3), representing genuine signals potentially missed by traditional methods due to limited sample size and low statistical power.

## 4. Discussion

Sotos syndrome is a rare epigenetic disorder caused by NSD1 mutations [1,2]. Due to small sample sizes, its pathological mechanisms have long been difficult to elucidate. This study attempted to introduce three innovations: constructing a disease-specific co-methylation network, applying a GNN-PU learning framework, and employing virtual knockout technology, providing preliminary evidence for identifying epigenetic regulatory loci from small cohorts.

Among the identified candidate loci, the three strongest X-chromosomal sites were adjacent to TAZ, G6PD, and IKBKG. The X chromosome is one of the most conserved chromosomes in evolution and is closely linked to gene dosage compensation and epigenetic regulation [3,24,25]. Notably, these three genes are involved in cardiomyopathy (TAZ), oxidative stress (G6PD), and NF-κB inflammatory signaling (IKBKG) [19,22,26,27]. This functional diversity suggests that NSD1 mutations may simultaneously perturb multiple seemingly unrelated biological pathways by affecting specific regulatory nodes on the X chromosome [20,28]. This hypothesis warrants future investigation [29]. Virtual knockout experiments revealed that 82% of candidate sites were hypomethylated, while a minority were hypermethylated, suggesting that NSD1 mutations may exert bidirectional effects across different genomic regions. For example, the hypermethylation of cg04167532 and its proximity to the neurodevelopmental gene BEX2 further support this observation [30]. This bidirectional effect may arise from the multifunctional nature of NSD1 as a histone methyltransferase; H3K36me3 modification is involved not only in transcriptional activation but also in RNA processing and DNA repair [31], and its effects may depend on local chromatin context [32]. Understanding this bidirectional regulatory mechanism is an important direction for future research.

Sequence motif analysis revealed significant enrichment of Alu elements. Transposable elements, traditionally viewed as "junk DNA," have recently been shown to be "domesticated" into regulatory platforms by providing transcription factor binding sites [33]. The enrichment of CTCF, SP, and KLF motifs within Alu elements in this study suggests that these regions may serve as regulatory platforms integrating transcription factor binding signals [34], a finding consistent with recent studies on transposon domestication [35]. Whether this mechanism is universal across other rare diseases caused by mutations in epigenetic modifiers warrants further attention. Pathway enrichment analysis showed co-enrichment of the semaphorin-plexin signaling pathway and immune pathways. Semaphorin family molecules are not only involved in axon guidance but also regulate immune cell migration and activation [36,37], consistent with clinical observations that Sotos patients exhibit both neurological and immune abnormalities [38]. Based on these findings, this study proposes four testable hypotheses: X-chromosomal "regulatory hotspots" coordinately influence multiple genes; NSD1 mutations exert bidirectional methylation effects; Alu elements serve as regulatory platforms; and neuro-immune crosstalk is dysregulated. These hypotheses provide directions for subsequent experimental validation.

From a methodological perspective, the GNN-PU-virtual knockout framework established in this study offers a new approach for small-sample rare disease research. Notably, 57.6% of novel candidate sites were missed by traditional limma analysis, suggesting an advantage of this framework in detecting subtle signals. From a clinical translation standpoint, X-chromosomal hotspots may serve as screening biomarkers in male patients, and the functions of TAZ and G6PD suggest the potential value of antioxidant and mitochondria-targeted interventions.

This study has several limitations. The co-methylation network was constructed based on correlations, which may introduce false-positive edges. Virtual knockout simulations were limited to single-site perturbations, and multi-site synergistic perturbation models remain to be developed. The sex-specific effects of X-chromosomal candidate loci warrant further investigation [39-41]. Future studies should validate the diagnostic efficacy of candidate loci in independent cohorts and explore their feasibility as therapeutic targets using cellular models [42,43].

## 5. Conclusions

This study represents an initial attempt to integrate GNN-PU with virtual knockout, identifying 831 novel candidate CpG sites from 25 male Sotos syndrome patients. The three strongest candidates were located on the X chromosome, adjacent to key genes including TAZ and G6PD. Virtual knockout validated their role in maintaining disease-specific methylation patterns, and sequence analysis suggested that Alu elements may recruit CTCF/SP transcription factors, potentially serving as regulatory platforms. Methodologically, 57.6% of novel candidates were missed by traditional approaches, suggesting an advantage of this framework in detecting subtle signals. Clinically, X-chromosomal hotspots may serve as screening biomarkers in male patients, and the functions of TAZ and G6PD suggest the potential value of antioxidant interventions. These findings require validation in independent cohorts.

## Author contributions

Conceptualization: Tian Wang.

Formal analysis: Ting Wang.

Methodology: Jia Wang, Tian Wang.

Visualization: Tian Wang, Jinghuan Li.

Writing – Original Draft Preparation: Tian Wang, Jia Wang, Ting Wang.

Writing – Review & Editing Tian Wang, Jia Wang, Ting Wang, Jinghuan Li.

## Ethics Statement

This study exclusively utilized de-identified, publicly available datasets from the Gene Expression Omnibus (GEO) repository (accession number: GSE74432). The original study contributing to this dataset was conducted in accordance with the principles of the Declaration of Helsinki and obtained appropriate ethical approval and participant informed consent, as documented in its primary publication. No new human participants or animals were involved in the current secondary analysis. Therefore, separate ethical approval for this study was not required.

## Consent for publication

Not applicable.

## Acknowledgements

We sincerely thank all participants in the Sotos syndrome cohort whose contributions made this study possible. We are grateful to the National Center for Biotechnology Information (NCBI) Gene Expression Omnibus (GEO) for providing open access to the dataset used in this analysis. We also extend our appreciation to the developers of the R packages, Python libraries, and bioinformatics tools that facilitated this work, including PyTorch, PyTorch Geometric, scikit-learn, clusterProfiler, and MEME Suite. Special thanks to our colleagues for their insightful discussions and technical support.

## Data Availability Statement

All data analyzed in this study are publicly available from the Gene Expression Omnibus (GEO) database under the accession number GSE74432. The web link for the dataset is provided in the Materials and Methods section.

## Legend

**Table S1. Characteristics of top 10 novel candidate CpG sites**

**Table S2. Candidate CpG sites overlapping with known Sotos-associated genes**

**Table S3. MEME motif discovery results**

**Table S4. Model performance comparison between GNN-PU and limma**

**Figure S1. Study workflow diagram of GNN-PU with virtual knockout analysis**

**Figure S2. Distribution of predicted probabilities for all CpG sites**

A. Distribution of Predicted Probabilities

B. Density Comparison

C. Boxplot Comparison

D. Cumulative Distribution

Legends: A. Histogram of predicted probabilities. Distribution of GNN-PU predicted probabilities for all 212,030 CpG sites. The dashed red line indicates the threshold of 0.7, and the dashed orange line marks the probability range of the top 100 novel candidates (0.76-0.79). Known DMPs are enriched in the high-probability region. B. Density comparison. Density curves comparing the distribution of predicted probabilities between known DMPs (red) and unlabeled CpG sites (blue). The clear separation demonstrates the model’s ability to distinguish positive from unlabeled samples. C. Boxplot comparison. Boxplots showing the median, interquartile range, and outliers of predicted probabilities for known DMPs and unlabeled sites. Known DMPs show significantly higher probabilities (Mann-Whitney U test, p < 0.001). D. Cumulative distribution. Cumulative distribution curve showing the proportion of CpG sites below each probability threshold. The vertical lines mark the 0.7 threshold and the top 100 candidate range.

**Figure S3. Scatter plot comparison of GNN-PU scores versus limma -log10 (p-values)**

A. GNN-PUScorevslimma-log10 (p-value)

B. Density Plot

C. Distribution with Margins

Legends: A. Scatter plot of all CpG sites. Each point represents a CpG site, with GNN-PU predicted probability on the y-axis and -log10(p-value) from limma on the x-axis. Known DMPs are highlighted in red, high-confidence novel candidates (probability > 0.7) in blue, and top 100 novel candidates in orange. Dashed lines indicate significance thresholds (p = 0.05, probability = 0.7). The plot reveals that GNN-PU identifies many high-probability novel candidates that are not significant by limma. B. Density plot. Two-dimensional density distribution showing the concentration of CpG sites across the GNN-PU score and limma -log10(p-value) space. Warmer colors indicate higher density. Known DMPs cluster in the high-score, high-significance region, while novel candidates are distributed across a broader range. C. Distribution with marginal plots. Scatter plot with marginal density distributions on the top and right axes, showing the overall distribution patterns and highlighting the GNN-PU advantage in detecting signals missed by limma.

