## Supplementary material for "A GNN-PU framework with virtual knockout for small-sample rare disease epigenomics": Table S1

**Table S1. Characteristics of top 10 novel candidate CpG sites**

| CpG | Predicted_Prob | Effect_Size | Direction | Methylation_Diff | N_Genes | Representative_Genes |
| --- | --- | --- | --- | --- | --- | --- |
| cg17767427 | 0.790 | -1.150 | Hypo → Hyper | -0.116 | 2 | KDM4B; UHRF1 |
| cg07950084 | 0.790 | -1.179 | Hypo → Hyper | -0.094 | 1 | ZNRF4 |
| cg03149749 | 0.787 | -1.901 | Hypo → Hyper | -0.104 | 8 | TUBGCP6; MAPK11; FAM116B |
| cg11667509 | 0.786 | -2.485 | Hypo → Hyper | -0.178 | 14 | ATP6AP1; SNORA70; FAM50A |
| cg26581933 | 0.785 | -1.951 | Hypo → Hyper | -0.192 | 15 | ATP6AP1; SNORA70; FAM50A |
| cg04167532 | 0.784 | 0.281 | Hyper → Hypo | 0.011 | 5 | TCEAL5; WBP5; NGFRAP1 |
| cg18813691 | 0.783 | -0.015 | Hypo → Hyper | -0.002 | 1 | BCOR |
| cg08757719 | 0.783 | 0.245 | Hyper → Hypo | 0.012 | 5 | TCEAL1; MORF4L2; TCEAL4 |
| cg10937494 | 0.782 | -0.078 | Hypo → Hyper | -0.004 | 5 | CD7; SECTM1; SLC16A3 |
| cg03000846 | 0.782 | 0.117 | Hyper → Hypo | 0.009 | 13 | RFNG; FASN; STRA13 |

NOTE: Predicted_Prob: GNN-PU predicted probability; Effect_Size: Cohen's d; Direction: Hypo → Hyper (hypomethylated in Sotos, simulated hypermethylation), Hyper → Hypo (hypermethylated in Sotos, simulated demethylation); Methylation_Diff: Δβ (Sotos - Control); N_Genes: genes within 100 kb.
