## Supplementary material for "A GNN-PU framework with virtual knockout for small-sample rare disease epigenomics": Table S2

**Table S2. Candidate CpG sites overlapping with known Sotos-associated genes**

| CpG ID | Overlap_Genes | All_Nearby_Genes | Effect_Size | Methylation_Diff | Predicted_Prob |
| --- | --- | --- | --- | --- | --- |
| cg11667509 | G6PD | FAM50A; SLC10A3; G6PD; FAM3A; GDI1; LAGE3; UBL4A; PLXNA3 | -2.49 | -0.18 | 0.79 |
| cg03149749 | MAPK12; MAPK11 | SAPS2; MAPK12; MAPK11; FAM116B; PLXNB2 | -1.90 | -0.10 | 0.79 |
| cg17767427 | KDM4B | UHRF1; KDM4B | -1.15 | -0.12 | 0.79 |
| cg04167532 | TCEAL7 | WBP5; NGFRAP1; T CEAL7 | 0.28 | 0.01 | 0.78 |
| cg05159604 | TAZ | TAZ, RPL10, FLNA, DNASE1L1, ATP6AP1, SNORA70, GDI1, EMD, FAM50A | -0.78 | -0.09 | 0.77 |
| cg22558562 | TAZ | TAZ, RPL10, FLNA, DNASE1L1, TKTL1, ATP6AP1, SNORA70, EMD | -0.65 | -0.072 | 0.76 |

NOTE：Overlap Genes: Known Sotos-associated genes within 100 kb of the CpG site (bold). Nearby Genes: All genes within 100 kb. Effect Size: Cohen's d from virtual knockout. Methylation Diff: Δβ (Sotos - Control). Predicted Prob: GNN-PU predicted probability.
