## Supplementary material for "A GNN-PU framework with virtual knockout for small-sample rare disease epigenomics": Table S3

**Table S3. MEME motif discovery results**

| Motif_ID | E_value | Width | | Sites | | Consensus | Potential_Identity | Matched_TF |
| --- | --- | --- | --- | --- | --- | --- | --- | --- |
| MEME-1 | 6.3e-159 | | 34 | | 21 | ATYCTCCYGCCTCAGCCTCCYRARTWGCTGGGAY | CTCF binding site | TFAP2 family (MA1596.1, p=1.15e-09) |
| MEME-2 | 1.5e-147 | | 41 | | 23 | TTTTTTTT...GAGACRGRGT... | Alu poly-T tail | ONECUT family (p<0.001) |
| MEME-3 | 2.5e-109 | | 30 | | 17 | CAGTGAGCYGAGATYGYRCCACTGCACTCC | Alu right arm | ZNF family |
| MEME-4 | 4.7e-053 | | 21 | | 33 | CCTCBRCCTCCYRGGYTCAAG | GC box / SP1 binding site | SP/KLF family (MA1587.1, p=1.64e-06) |
| MEME-5 | 1.0e-051 | | 44 | | 45 | GAMHWWMADDRHAAAA... | poly-A rich region | ONECUT family (p<0.001) |

NOTE：Motif ID: Identifier of the motif discovered by MEME. E-value: statistical significance (smaller values indicate higher significance). Width: length of the motif in base pairs. Sites: number of input sequences containing the motif. Consensus: representative sequence of the motif. Potential Identity: predicted biological function based on sequence characteristics. Matched TF: transcription factors identified by TOMTOM alignment against the JASPAR database, with corresponding p-values.
