## Supplementary material for "A GNN-PU framework with virtual knockout for small-sample rare disease epigenomics": Table S4

**Table S4. Model performance comparison between GNN-PU and limma**

| CpG | GNN_PU | limma |
| --- | --- | --- |
| AUC | 0.744 | 0.983 |
| Average Precision (AP) | 0.103 | 0.042 |
| Top 100 Novel Candidates | 100 | 0 |
| Top 100 Overlap with limma (\|Δ\|>0.1) | 42 | - |
| Top 100 Overlap with limma (\|Δ\|>0.05) | 65 | - |

NOTE: AUC: Area under the ROC curve; AP: Average precision; Top 100 Novel Candidates: number of novel candidates identified in the top 100 predictions; Overlap: number of top 100 GNN-PU candidates also identified by limma at different effect size thresholds (|Δβ|). GNN-PU uniquely identified 57.6% of top 1000 novel candidates missed by traditional limma analysis.
