## Supplementary figures and images for "A GNN-PU framework with virtual knockout for small-sample rare disease epigenomics"

### Figure S1

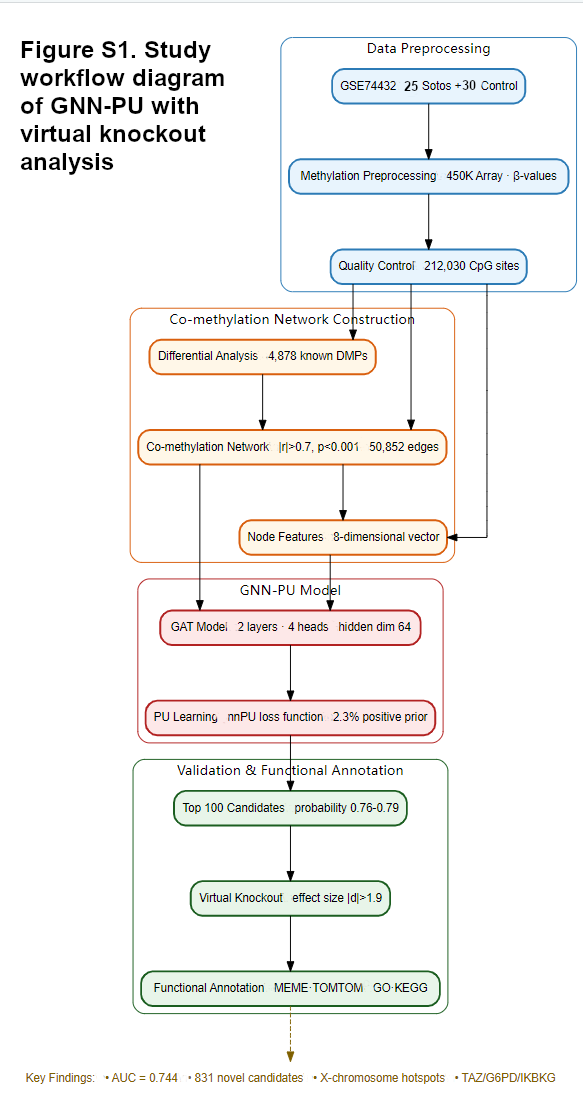

### Figure S2

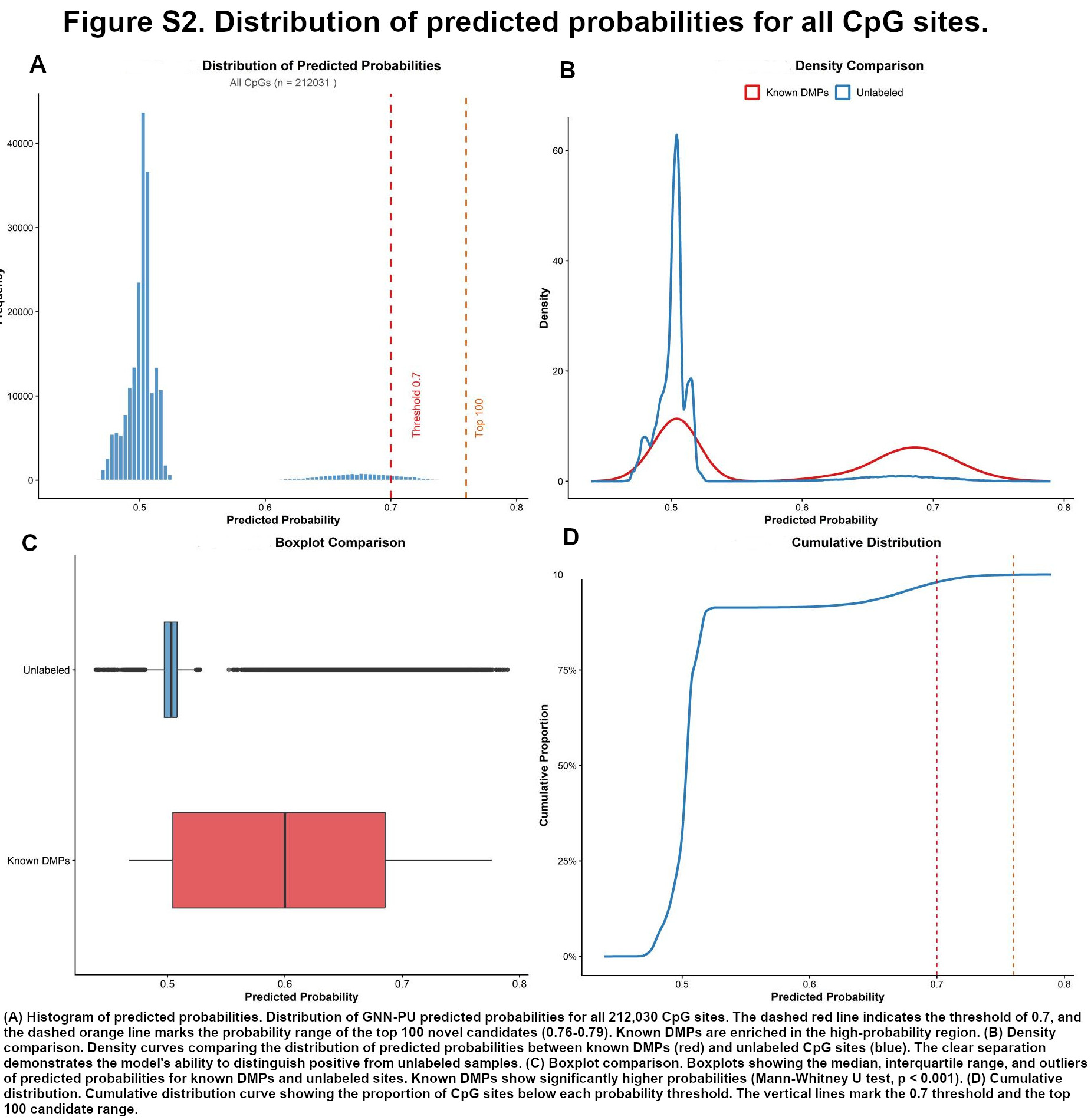

### Figure S3

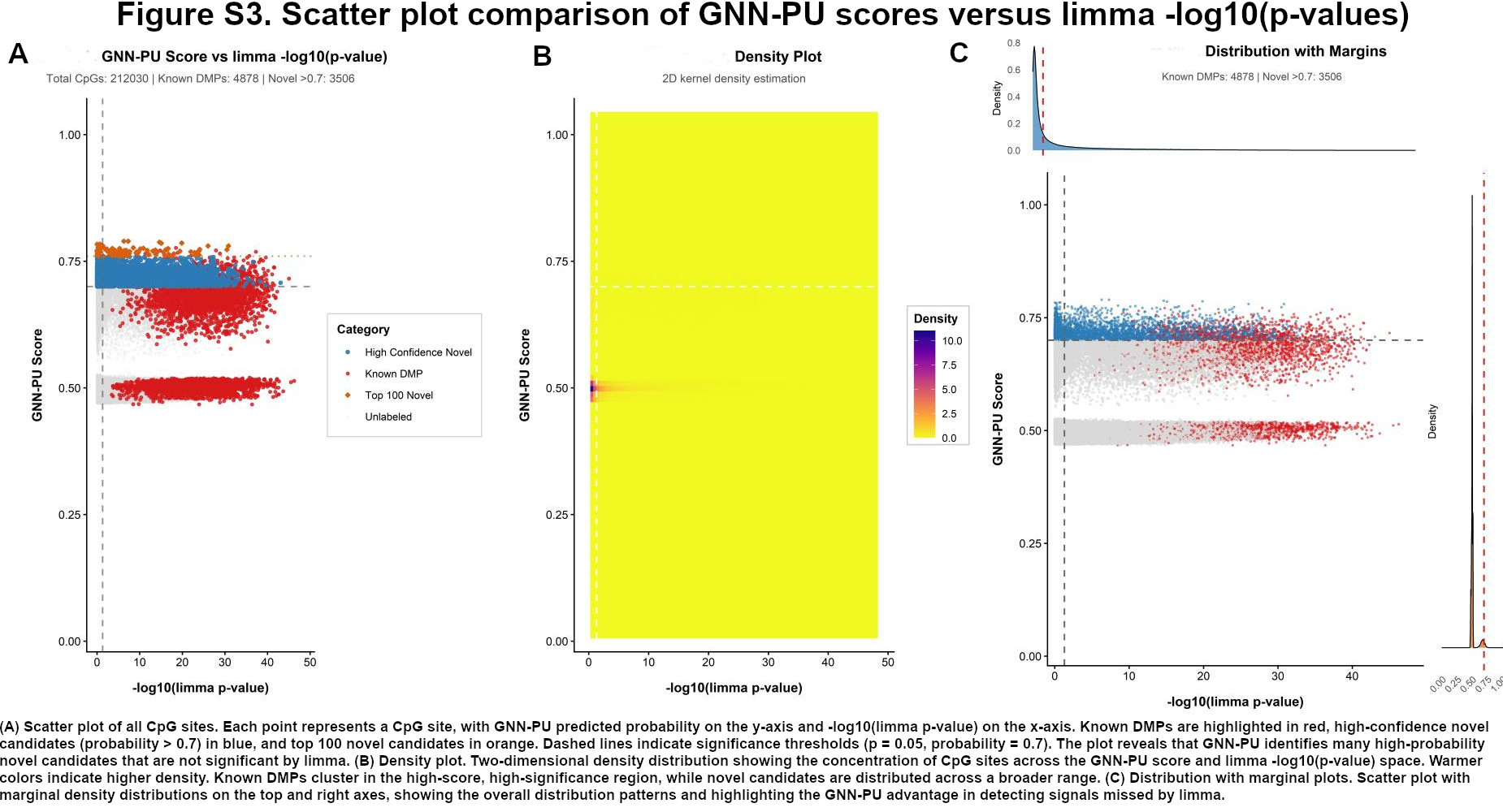
